# Subnational risk of Bundibugyo virus disease from the Democratic Republic of the Congo into neighbouring countries: A modelling study

**DOI:** 10.64898/2026.12.21.26371096

**Authors:** Joy K. Nthiwa, Paul O. Ouma, Kyeng Mercy, Brian Njuguna, Oumaima Laraj, Njoki Kimani, Purity W. Nyaikamba, Freddy Bangelesa, Jacques Kanku, Heritier Yalungu, Emmanuel Okunga, Andrew Mbala, Viviane Kuissi, Gerry Mtike, Etian K. Luc, S.M. Thumbi, Nyamai Mutono

## Abstract

**Background:** The 2026 Bundibugyo virus disease (BVD) outbreak in the Democratic Republic of Congo (DRC), a Public Health Emergency of International Concern, has spread across borders. Neighbouring countries must decide where to focus surveillance and preparedness, but conventional importation models assign near certain risk to every connected destination. We aimed to estimate subnational risk of BVD importation from the DRC into its contiguous countries.

**Methods:** In this modelling study, we estimated the prevalence of potentially infected individuals across DRC health zones (cases reported 15 May to 2 October 2026) and linked it to mobile-phone derived mobility data and 73 land and lake corridors connecting to 56 destination areas. Border-zone prevalence was weighted by the relative numbers of residents and visitors from affected zones. We estimated mean daily probabilities of at least one imported infection for 5-11 October 2026 compared with a conventional-connectivity-based approach, and varied travel assumptions in sensitivity analyses.

**Findings:** Uganda had the highest mean daily importation probability (0.107, 95% simulation interval [SI] 0.005-1.000), equivalent to about one introduction every 9 days, and about 26 times that of Rwanda (0.004, 95% SI <0.001-0.242). All other countries were at 0.003 or lower. Only five of 56 destination areas (26 districts and 30 towns), all in western Uganda, had a daily probability of at least 0.01. The conventional approach gave probabilities of at least 0.89 for all nine countries. Uganda remained the highest-risk country across all sensitivity analyses.

**Conclusions:** BVD importation risk was concentrated in a few highly connected western Ugandan districts and depended on infection prevalence among people available to travel. Despite wide simulation intervals, accounting for who is present in border areas turned near certain, undifferentiated estimates into a robust ranked set of countries and districts that can guide where to target surveillance, diagnostics and cross-border coordination.

## Introduction

Bundibugyo virus disease (BVD) is a severe and potentially fatal disease caused by Bundibugyo virus (BDBV), a member of the genus Orthoebolavirus within the family *Filoviridae*.[1] Before 2026, BDBV had caused only two documented outbreaks, in western Uganda in 2007-2008 and in the DRC in 2012, with case-fatality ratios of 20-50%.[2,3] Transmission occurs through direct contact with blood or other bodily fluids of infected or deceased persons and may be amplified within households, health-care settings and funeral practices.[4] No vaccine or therapeutic is licensed for BVD, so outbreak control depends on early detection and isolation, contact tracing, infection prevention and control, and safe burial.[5]

On 15 May 2026, the DRC declared a BDBV outbreak following confirmation of cases in Ituri Province, initially in the Rwampara, Mongbwalu and Bunia health zones.[1] On 17 May 2026, the World Health Organization (WHO) declared the outbreaks in the DRC and Uganda a Public Health Emergency of International Concern (PHEIC), and on 18 May the Africa Centres for Disease Control and Prevention (Africa CDC) declared a Public Health Emergency of Continental Security. Uganda subsequently reported several imported cases, with onward transmission among contacts and health-care workers, demonstrating the potential for spread beyond the outbreak epicentre.

The risk of further geographic spread depends on the interaction between transmission dynamics and human mobility. Eastern DRC is connected to neighbouring countries through extensive formal and informal mobility networks associated with trade, transport corridors, mining, markets and family ties.[4,5] Armed conflict and fragile health systems further complicate surveillance and response.[6] Internal movement within the DRC can connect outbreak-affected health zones to border areas that then serve as pathways for international spread.[4,5]

Previous modelling studies have assessed the potential geographic spread and international exportation of BDBV using epidemic intensity, population distribution and human mobility.[7–9] However, importation risk among the countries bordering the DRC remains incompletely characterised, particularly at subnational level. National estimates can mask substantial heterogeneity among border areas, and assessments based only on direct connectivity with affected locations may not capture internal population movements linking affected health zones to cross-border corridors.[10]

This study aimed to quantify the subnational risk of BDBV importation from DRC health zones into the nine contiguous countries by linking estimates of infection prevalence in DRC health zones with internal and cross-border population mobility, and to examine how uncertainty in the travel behaviour of infected individuals affects these estimates. By identifying the source health zones, mobility corridors and destination areas contributing most to importation risk, we sought to inform geographically targeted cross-border surveillance and preparedness.

## Methods

### Ethics statement

This study used aggregated counts of confirmed cases by health zone from publicly released situation reports, aggregated mobility estimates and published cross-border mobility data; no individual-level data were used. Ethical approval was not required.

### Study design

We developed a stochastic modelling framework to estimate the probability of cross-border importation of BDBV from DRC health zones into the nine countries sharing a land or lake border with the DRC (Angola, Burundi, Central African Republic, Republic of the Congo, Rwanda, South Sudan, Tanzania, Uganda and Zambia), at national and subnational level. Following Cope et al.,[11] importation risk was estimated by combining infection prevalence in DRC health zones with internal and cross-border population mobility. Estimates were generated for each subnational destination area and aggregated to national level.

### Case data and estimation of prevalence of potentially infected people in DRC health zones

Daily confirmed BDBV cases by health zone were obtained from Institut National de Santé Publique (INSP) situation reports from 15 May to 2 October 2026, compiled and openly released by the Institut National de Recherche Biomédicale (INRB).[12] Confirmation dates were shifted back by the median onset-to-confirmation delay of 6 days to approximate incidence by symptom onset. Following WHO operational guidance, health zones without a confirmed case in the preceding 21 days (the maximum incubation period) were considered to have no active transmission and were excluded for that reporting week.[13]

For each health zone with at least 15 confirmed cases, the time-varying effective reproduction number (*R_t_*) was estimated with EpiEstim using 7-day sliding windows and a gamma-distributed serial interval (mean 15.3 days, SD 9.3 days).[14,15]

The numbers of exposed and infectious individuals in each health zone were estimated with a discrete-time Susceptible-Exposed-Infectious-Recovered (SEIR) model with disease-induced mortality, driven by that health zone’s *R_t_* series and projected to the end of the reporting week with the most recent *R_t_* held constant (Fig 1). For each modelled health zone, initial numbers of exposed and infectious individuals were scaled to the observed daily incidence by least squares (Supplementary methods).

**Figure 1:**
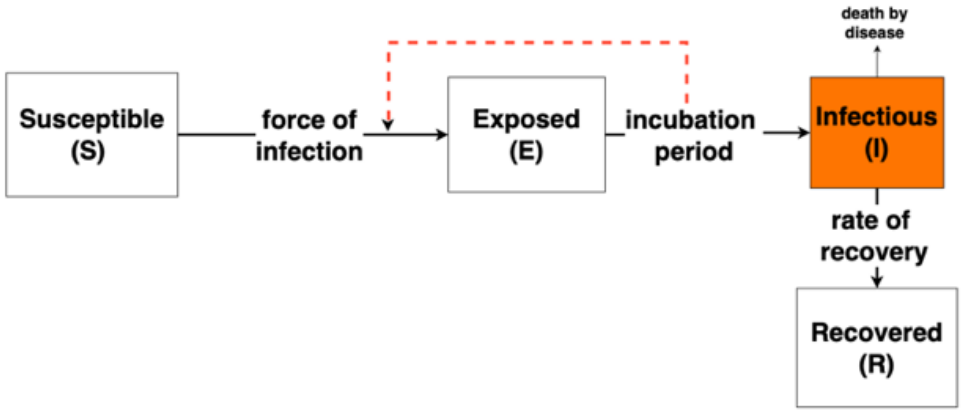
Schematic diagram of the transmission model used to estimate the risk of importing Bundibugyo virus disease from the DRC to the nine neighbouring countries. Transmission in the DRC is driven by the time-varying reproduction number estimated from confirmed case data. Travellers leaving the DRC are drawn from the susceptible (S), exposed (E), infectious (I) and recovered (R) compartments of the source population. The proportion of travellers who are exposed or infectious is combined with daily land or lake travel volumes to give the probability of at least one exposed or infectious traveller entering the destination.

### Mobility data

Internal movement between DRC health zones was derived from Flowminder estimated relocation data (version 2.0) as the mean monthly flow from May 2025 to April 2026.[12,16] Of 519 DRC health zones, 468 (90.2%) were represented; health zones without observed mobility links received zero weight.

Because relocations represent changes in residence rather than daily presence, monthly flows were converted to daily visitors using a calibration factor (median 7.57; IQR 4.77-13.33) derived from Flowminder 21-day short-trip cohorts in the two initial outbreak foci in Ituri and North Kivu (Supplementary methods).

Cross-border mobility corridors were compiled from International Organization for Migration (IOM) Displacement Tracking Matrix population mobility mapping and flow monitoring reports, point-of-entry surveys and Economic Community of Central African States border-mapping exercises undertaken with the WHO African region.[17] The network comprised 73 corridors connecting 50 DRC border health zones to 56 destination areas.

For comparability across corridors and countries, daily traveller numbers on all 73 corridors were sampled from a Poisson distribution with a common mean of 1,000 per day, as observed counts were available for only 17 corridors, mostly in Uganda.

### Estimation of infected-traveller prevalence

For health zone *c*, the prevalence of potentially infected travellers (exposed or infectious) at time *t* was defined as:

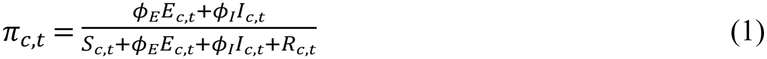

where *S*, *E*, *I* and *R* denote susceptible, exposed, infectious and recovered individuals, and *φ_E_* and *φ_I_* the relative probabilities that exposed and infectious individuals undertake cross-border travel; in the primary analysis, *φ_E_* = *φ_I_* = 1.

### Mobility-weighted prevalence in border health zones

Following Sattenspiel and Dietz, and Citron et al.,[18,19] infected-traveller prevalence in each border health zone *u* was estimated among all individuals present within the zone, residents and visitors from connected feeder health zones, rather than summed across connected zones:

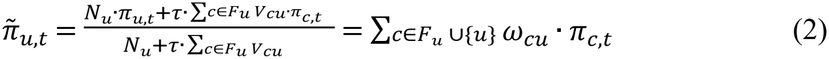

where *N_u_* is the resident population of border zone *u* and *V_cu_* the daily number of visitors from feeder health zone *c* in its feeder set *F_u_*, each with that zone’s share *π_c_*_,*t*_; the weights *ω_uu_* = *N_u_*/*D_u_* and *ω_cu_* = *τ* · *V_cu_*/*D_u_*, where *D_u_* = *N_u_* +*τ* · ∑ *c V_cu_* , sum to one. The transit factor *τ* is the relative likelihood that a visitor from a feeder zone, rather than a resident, crosses the border; when *τ* = 1, residents and visitors contribute in proportion to their numbers. For comparison, risk was also estimated with a conventional approach that sums prevalence across all connected health zones (Supplementary methods).

### Estimation of importation risk

For destination area *a* linked to the set *Z_a_* of DRC border health zones, the daily probability that at least one exposed or infectious traveller entered the area was obtained by combining zones with the complement rule, assuming independence between them:

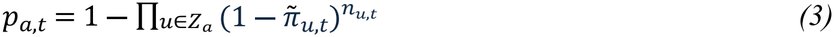

where *n_u_*_,*t*_, the daily number of travellers from border health zone *u*, follows a Poisson distribution with mean 1,000, and the median over 1,000 draws was taken for each zone. National risk applied the same rule across all distinct DRC border health zones linked to the country.

### Sensitivity analyses and reporting

We varied three assumptions: the relative travel propensity of infectious individuals *φ_I_* (1, 0.75, 0.5 and 0.25, with *φ_E_*= 1); the transit factor *τ* (1, 10 and 100), representing increasing contributions of visitors relative to residents among border-crossing populations; and the mean daily number of travellers per corridor (500, 1,000 and 1,500). All combinations of *φ_I_* and *τ* were evaluated.

To assess the stability of the national ranking, we ranked countries in each of 500 joint stochastic simulations of the transmission model under the main scenario (*τ* = 1, *φ_I_*= 1) and report the proportion of simulations in which each country ranked first and ranked in the top three (Supplementary methods).

Point estimates are medians over 1,000 Poisson draws of daily traveller numbers, applied to the deterministic transmission estimates; 95% simulation intervals (SI) reflect transmission uncertainty from 500 stochastic simulations (Supplementary methods). Results are the mean daily probability of at least one importation during 5-11 October 2026. Analyses used R version 4.6.1.

### Role of Funding Source

The funders had no role in study design, data collection, data analysis, data interpretation, or writing of the manuscript.

## Results

### Source health zones in the DRC

By 2 October 2026, the DRC had reported 8,442 confirmed BVD cases and 4,080 confirmed deaths. Between 11 September and 2 October 2026, active BDBV transmission was recorded in 36 DRC health zones (Supplementary Fig SR 1). Cases were concentrated in Ituri Province, particularly Bunia (1,759 cases), Rwampara (1,104), Nizi (784) and Mongbwalu (706), which together accounted for more than half of all reported confirmed cases (4,353; 51.6%), with a secondary focus in North Kivu Province, including Katwa (579 cases), Beni (376) and Butembo (272). Health-zone *R_t_* estimates are shown in Supplementary Fig SR 1.

### National importation risk

For the week of 5-11 October 2026, Uganda had the highest estimated mean daily probability of at least one imported BDBV infection (0.107, 95% SI 0.005-1.000; *τ*=1; Table 1). Risk was substantially lower in Rwanda (0.004), South Sudan (0.003) and the Republic of the Congo (0.001), and below 0.001 in Burundi, Angola, Tanzania, the Central African Republic and Zambia. The conventional approach gave probabilities of at least 0.89 in all nine countries; mobility weighting lowered estimates most where border zones received few visitors from affected areas (Supplementary Table SR 1).

**Table 1:**
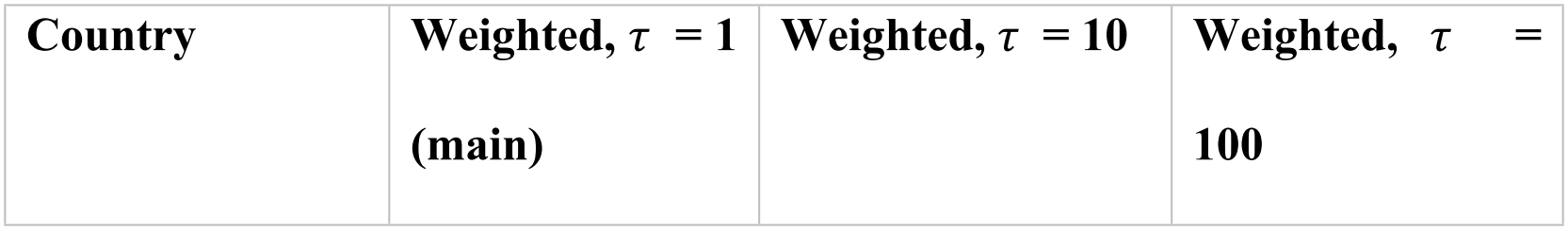
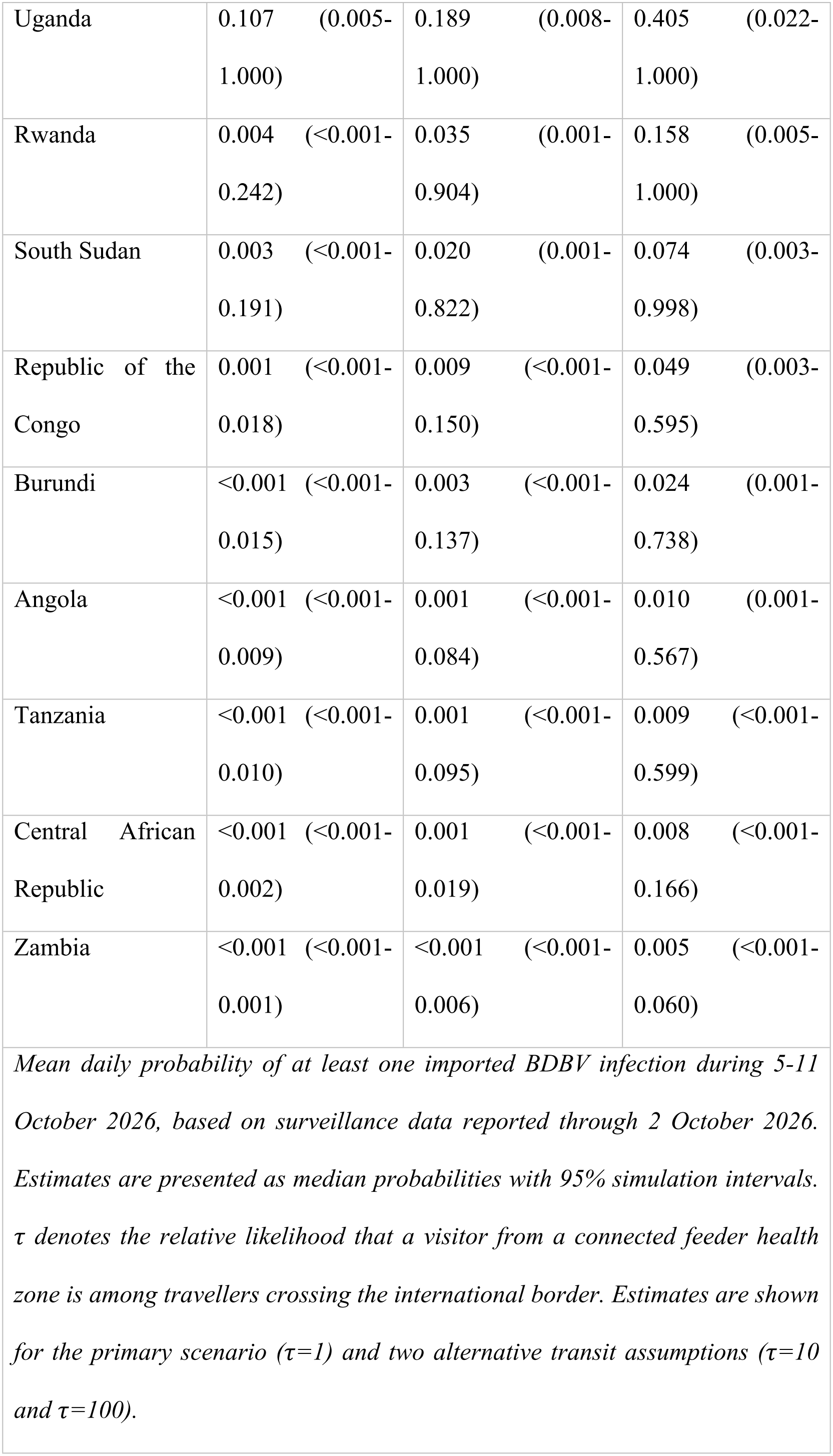
National risk of cross-border importation of BVD from the DRC.

| **Country** | **Weighted, *τ* = 1 (main)** | **Weighted, *τ* = 10** | **Weighted, *τ* = 100** |
|---|---|---|---|
| Uganda | 0.107 (0.005-1.000) | 0.189 (0.008-1.000) | 0.405 (0.022-1.000) |
| Rwanda | 0.004 (<0.001-0.242) | 0.035 (0.001-0.904) | 0.158 (0.005-1.000) |
| South Sudan | 0.003 (<0.001-0.191) | 0.020 (0.001-0.822) | 0.074 (0.003-0.998) |
| Republic of the Congo | 0.001 (<0.001-0.018) | 0.009 (<0.001-0.150) | 0.049 (0.003-0.595) |
| Burundi | <0.001 (<0.001-0.015) | 0.003 (<0.001-0.137) | 0.024 (0.001-0.738) |
| Angola | <0.001 (<0.001-0.009) | 0.001 (<0.001-0.084) | 0.010 (0.001-0.567) |
| Tanzania | <0.001 (<0.001-0.010) | 0.001 (<0.001-0.095) | 0.009 (<0.001-0.599) |
| Central African Republic | <0.001 (<0.001-0.002) | 0.001 (<0.001-0.019) | 0.008 (<0.001-0.166) |
| Zambia | <0.001 (<0.001-0.001) | <0.001 (<0.001-0.006) | 0.005 (<0.001-0.060) |

*Mean daily probability of at least one imported BDBV infection during 5-11 October 2026, based on surveillance data reported through 2 October 2026. Estimates are presented as median probabilities with 95% simulation intervals. τ denotes the relative likelihood that a visitor from a connected feeder health zone is among travellers crossing the international border. Estimates are shown for the primary scenario (τ=1) and two alternative transit assumptions (τ=10 and τ=100).*

Uganda ranked highest in every simulation, with a point estimate about 26 times that of Rwanda, the next highest-risk country (median ratio across simulations 24.5, 95% interval 4.2-150.9; Supplementary Table SR 2). If transmission and mobility remained at the levels of the projection week, this would correspond to approximately one introduction every nine days in Uganda, compared with one every eight months in Rwanda.

Risk increased in all countries when visitors from outbreak-affected areas were assumed more likely than residents to cross the border (Table 1). From *τ*=1 to *τ*=100, Uganda’s risk increased nearly fourfold (0.107 to 0.405), and Rwanda’s and South Sudan’s increased to 0.158 and 0.074, respectively; the rank order of countries was unchanged.

### Subnational importation risk

Risk varied within and between countries. Of the 56 destination areas evaluated, only five, all in Uganda, exceeded a mean daily importation probability of 0.01 (Table 2, Fig 2): Rubirizi (0.058, 95% SI 0.002-1.000), Bundibugyo (0.050, 0.001-0.758), Kasese (0.043, 0.001-0.213), and Kikuube and Ntoroko (0.039, 0.002-0.873 each). A further eleven Ugandan destinations, including Pakwach, Goli, Arua City, Madi Okollo and Nebbi, had probabilities between 0.001 and 0.01 (Supplementary Table SR 3).

**Figure 2:**
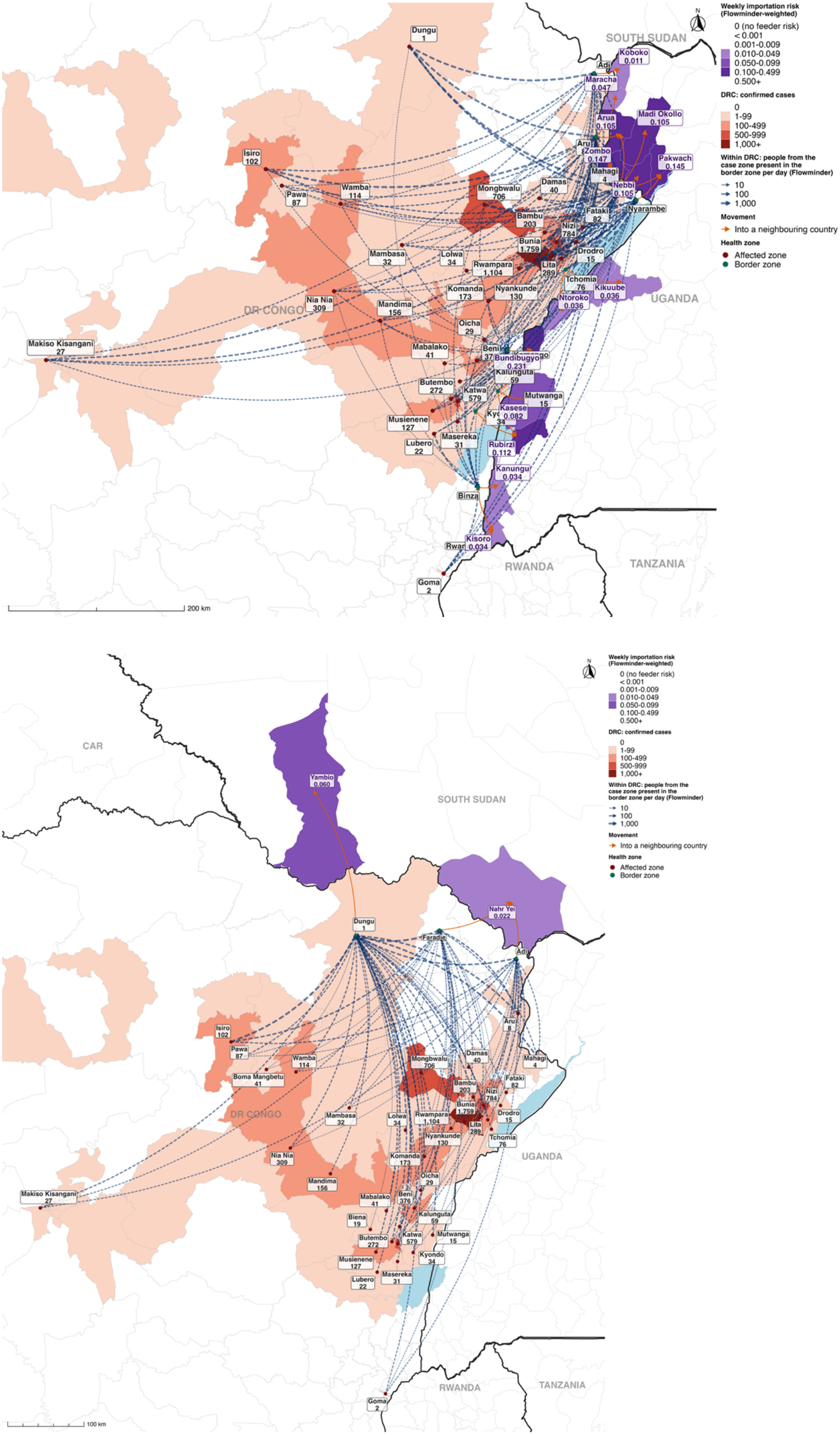
Subnational risk of BDBV importation during the week of 5-11 October 2026 for Uganda (top) and South Sudan (bottom). Mean daily probability of at least one imported infection into destination areas under the scenario (τ = 100, φ_I_ = 1). The maps for the other countries and other scenarios are in the supplementary material.

**Table 2:**
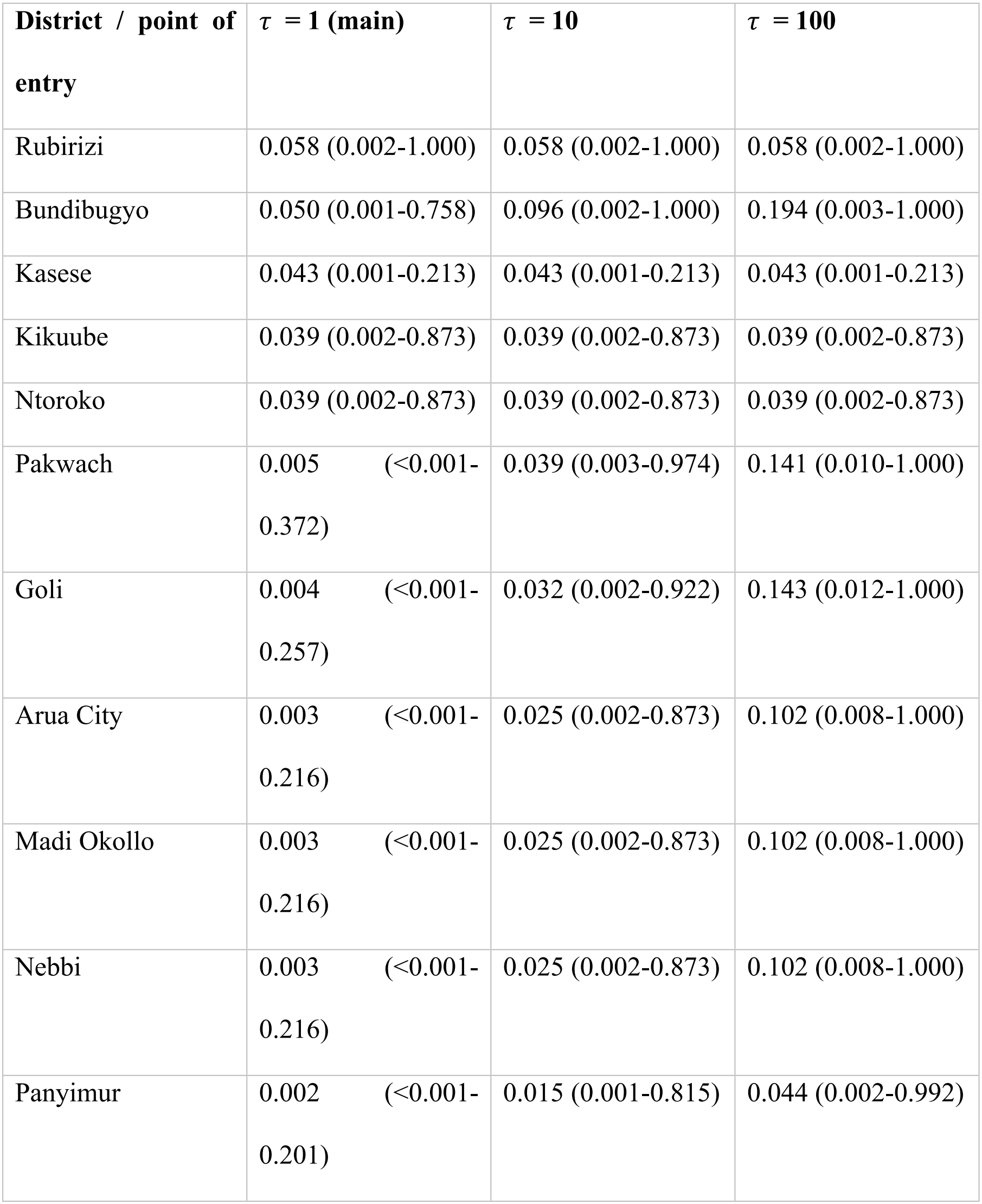
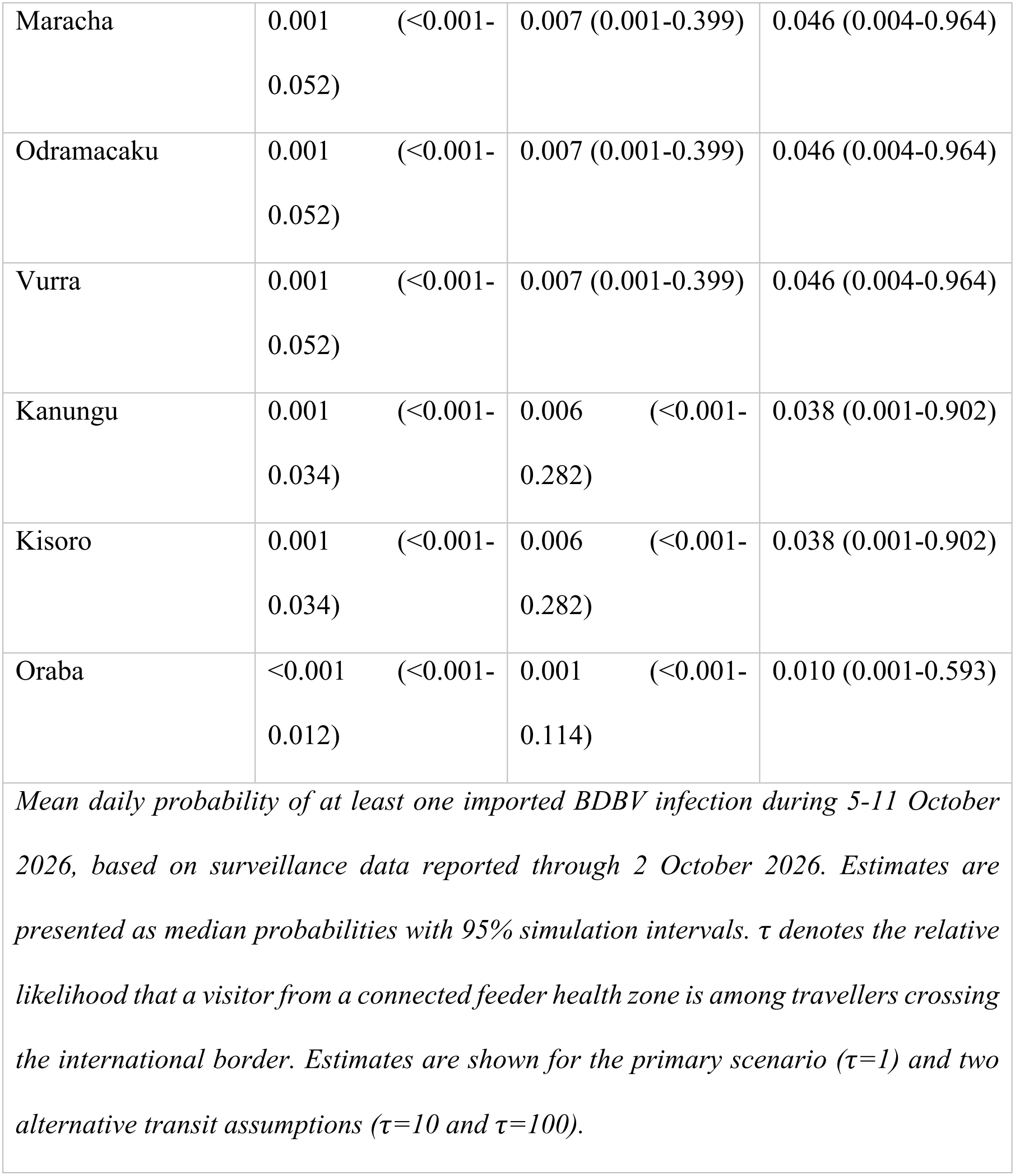
Sub-national risk of cross-border importation of BDBV from the DRC to Uganda at subnational level.

| **District / point of entry** | *τ* **= 1 (main)** | *τ* **= 10** | *τ* **= 100** |
|---|---|---|---|
| Rubirizi | 0.058 (0.002-1.000) | 0.058 (0.002-1.000) | 0.058 (0.002-1.000) |
| Bundibugyo | 0.050 (0.001-0.758) | 0.096 (0.002-1.000) | 0.194 (0.003-1.000) |
| Kasese | 0.043 (0.001-0.213) | 0.043 (0.001-0.213) | 0.043 (0.001-0.213) |
| Kikuube | 0.039 (0.002-0.873) | 0.039 (0.002-0.873) | 0.039 (0.002-0.873) |
| Ntoroko | 0.039 (0.002-0.873) | 0.039 (0.002-0.873) | 0.039 (0.002-0.873) |
| Pakwach | 0.005 (<0.001-0.372) | 0.039 (0.003-0.974) | 0.141 (0.010-1.000) |
| Goli | 0.004 (<0.001-0.257) | 0.032 (0.002-0.922) | 0.143 (0.012-1.000) |
| Arua City | 0.003 (<0.001-0.216) | 0.025 (0.002-0.873) | 0.102 (0.008-1.000) |
| Madi Okollo | 0.003 (<0.001-0.216) | 0.025 (0.002-0.873) | 0.102 (0.008-1.000) |
| Nebbi | 0.003 (<0.001-0.216) | 0.025 (0.002-0.873) | 0.102 (0.008-1.000) |
| Panyimur | 0.002 (<0.001-0.201) | 0.015 (0.001-0.815) | 0.044 (0.002-0.992) |
| Maracha | 0.001 (<0.001-0.052) | 0.007 (0.001-0.399) | 0.046 (0.004-0.964) |
| Odramacaku | 0.001 (<0.001-0.052) | 0.007 (0.001-0.399) | 0.046 (0.004-0.964) |
| Vurra | 0.001 (<0.001-0.052) | 0.007 (0.001-0.399) | 0.046 (0.004-0.964) |
| Kanungu | 0.001 (<0.001-0.034) | 0.006 (<0.001-0.282) | 0.038 (0.001-0.902) |
| Kisoro | 0.001 (<0.001-0.034) | 0.006 (<0.001-0.282) | 0.038 (0.001-0.902) |
| Oraba | <0.001 (<0.001-0.012) | 0.001 (<0.001-0.114) | 0.010 (0.001-0.593) |

*Mean daily probability of at least one imported BDBV infection during 5-11 October 2026, based on surveillance data reported through 2 October 2026. Estimates are presented as median probabilities with 95% simulation intervals. τ denotes the relative likelihood that a visitor from a connected feeder health zone is among travellers crossing the international border. Estimates are shown for the primary scenario (τ=1) and two alternative transit assumptions (τ=10 and τ=100).*

Outside Uganda, only three destination areas had a daily probability of at least 0.001: Rubavu in Rwanda (0.004), Yambio in South Sudan (0.002) and Zanaga in the Republic of the Congo (0.001); all others were below 0.001. Six destinations had no estimated importation risk because their connected DRC border health zones had no documented mobility links to outbreak-affected areas (Supplementary Table SR 3).

### Sensitivity to travel assumptions

Reducing the relative travel propensity of infectious individuals (*φ_I_*) from 1 to 0.25 reduced Uganda’s risk by 47.7% (0.107 to 0.056), with comparable proportional reductions in other countries (Supplementary Table SR 1). The ranking of countries was unchanged, apart from Angola and Tanzania; estimated risks were almost equal.

The transit factor *τ* had a larger effect. From *τ* =1 to *τ* =100, risk rose most in Uganda’s West Nile corridor, from 0.005 to 0.141 in Pakwach and from 0.004 to 0.143 in Goli, and in Bundibugyo (0.050 to 0.194). Risk was unchanged in Rubirizi (0.058), Kasese (0.043), Kikuube (0.039) and Ntoroko (0.039), which are fed only by DRC border zones with their own transmission (Mutwanga, Kyondo and Tchomia), so their risk depends on residents rather than visitors (Supplementary Table SR 3; Supplementary Figs SR 2-SR 8).

Risk changed almost in proportion to traveller volume: for Uganda, 0.055 at 500 travellers per day, 0.107 at 1,000 and 0.156 at 1,500 (Supplementary Tables SR 4-SR 6). The national ranking was unchanged across all volumes and values of τ, and the same five Ugandan districts had the highest risk under each volume, with Rubavu remaining the highest-risk area outside Uganda (Supplementary Table SR 7). The national ranking was also stable to uncertainty in transmission: Rwanda and South Sudan ranked in the top three in 99.2% and 97.8% of simulations, respectively (Supplementary Table SR 8).

## Discussion

Of the nine countries bordering the DRC, Uganda had the highest estimated risk of BDBV importation. At subnational level, importation risk was determined not simply by geographical proximity but by population connectivity, and its magnitude and spatial distribution were strongly influenced by assumptions about the mobility of visitors and residents within border zones.

The concentration of risk in Uganda is epidemiologically plausible and consistent with the observed trajectory of the outbreak. Throughout most of the study period, transmission was centred in health zones in Ituri and North Kivu provinces, which are closely connected to western Uganda through dense networks of trade, labour migration and cross-border movement.[7] Similar patterns have been reported for other filovirus and emerging infectious disease outbreaks, in which mobility structure, rather than geographical distance alone, shaped pathogen dissemination.[7,8,20]

During this outbreak, Uganda has experienced repeated cross-border introductions and sustained onward transmission following importation.[20] Kenya has since reported its first imported BDBV case, a traveller who entered Uganda at the Kasindi-Mpondwe crossing in Kasese district, one of the five highest-risk districts in our model, before flying to Nairobi from Entebbe. Although our model estimates only direct importation from the DRC, not onward spread through intermediate countries, this case shows that spread beyond the contiguous countries can occur while transmission persists in the DRC, and Uganda’s high estimated risk makes it a plausible route for wider regional dissemination.

Our national ranking is consistent with previous assessments of this outbreak, which, using different modelling approaches, identified South Sudan and Rwanda among the highest-risk neighbouring countries and the Republic of the Congo as the only contiguous country at low risk.[8,21] Our study adds two elements to these national assessments. First, we estimate importation risk from affected DRC health zones to individual districts and towns in neighbouring countries. Second, we weight each border health zone’s infection prevalence by the people present there, residents and visitors from affected zones, rather than assuming full contribution from every connected zone.

Risk was also heterogeneous at subnational level. Although Uganda had the highest national probability of importation, risk was concentrated in five western districts, and outside Uganda only three destination areas had an estimated probability of at least 0.001. Because preparedness activities are implemented at points of entry, health facilities, districts and communities, and national estimates can mask local variation, identifying priority districts provides a more actionable basis for surveillance, laboratory readiness, rapid response planning and cross-border coordination than national assessments.

Our findings also have methodological implications. Conventional approaches estimate the risk associated with a border area by aggregating transmission intensity across all epidemiologically connected source locations.[22] Under this formulation, importation probabilities approached certainty for all nine neighbouring countries, providing little ability to distinguish relative risk across destinations. Incorporating the populations present within border health zones produced estimates spanning more than three orders of magnitude, because importation risk depends on infection prevalence among people available to travel rather than among all connected populations.[23] Ignoring this denominator effectively assumes that all individuals crossing a border come from outbreak-affected locations, which can substantially inflate estimates of importation risk.

Sensitivity analyses showed that importation risk was influenced more by assumptions about transit movement than by assumptions about travel during infectiousness. Risk in West Nile and south-western Uganda rose substantially when visitors were assumed to be more likely than residents to cross the border, whereas risk in districts fed only by border health zones with their own transmission, such as Kasese and Rubirizi, was unaffected. Better data on onward mobility, particularly distinguishing resident from transit populations at points of entry, would improve future risk assessments.[24]

These findings have several implications for preparedness. First, cross-border public health agreements between the DRC and its neighbours should be institutionalised, with particular attention to the high-risk corridors identified in this study, so that contacts and mobile populations can be tracked in real time and responses coordinated across borders. Second, surveillance, laboratory diagnostic readiness and rapid response teams should be concentrated in the specific high-risk districts rather than spread uniformly across all border regions. Third, syndromic screening and contact-tracing capacity should be strengthened along major trade and labour-migration routes, particularly for travellers from health zones with high transmission in Ituri and North Kivu. Finally, the imported case in Kenya, linked to travel through Uganda, shows that countries without a border with the DRC should also maintain heightened surveillance.

Our approach has several strengths. It links transmission dynamics estimated at health-zone level within the DRC to cross-border risk using mobility data, including Flowminder estimates of movement within the DRC. It estimates risk at subnational level, the scale at which surveillance, laboratory and response capacity are deployed. And it weights each border zone’s infection prevalence by who is likely to be present and to cross, residents and visitors from affected zones, rather than assuming every connected zone contributes in full.

This study also had several limitations. First, estimates depended on the completeness and timeliness of surveillance data from the DRC; under-ascertainment, reporting delays and variation in surveillance intensity could affect estimates of transmission and importation risk. This is likely to matter most in border health zones, where case detection is often weaker than in the main outbreak areas: under-reporting there would lower the estimated prevalence among residents and could keep a health zone below the 15-case threshold for modelling as a transmission source, underestimating importation risk, although the scenarios giving more weight to visitors from better-documented zones partly offset this. Second, epidemiological parameters (incubation period, infectious period and case fatality) were adapted from published estimates; if the natural history in the current outbreak differs, transmission and prevalence estimates would shift accordingly. Third, mobility data do not fully capture informal or undocumented movement across porous land and lake borders, which is likely to be particularly important in eastern DRC. Fourth, observed traveller volumes were available for only 17 of 73 corridors, so a common volume was assumed for all routes. Because importation probability scales almost linearly with volume when prevalence is low, absolute risk on any corridor is uncertain, although the ranking of countries and subnational areas was unchanged across travel volumes. Fifth, we considered land and lake routes only; air travel was not included, so risk may be underestimated for destinations connected to affected areas mainly by air, such as capital cities with direct flights from eastern DRC. Sixth, projections beyond the observation period assumed continuation of recent transmission conditions and should not be interpreted as forecasts of outbreak size, and we did not formally compare predictions with importations observed after the projection period. Finally, the model estimates the probability of introduction rather than of sustained transmission, which would also depend on local contact patterns, detection delays, health-system readiness and the effectiveness of response measures in receiving locations.

## Conclusion

The risk of regional spread during the 2026 BDBV outbreak was concentrated within a limited number of mobility corridors and destination districts rather than distributed uniformly across neighbouring countries. Integrating transmission dynamics with mobility-informed representations of border populations provides a more realistic and operationally useful assessment of importation risk than approaches based solely on epidemiological connectivity, and can support more targeted surveillance, more efficient allocation of preparedness resources and earlier detection of cross-border spread.

## Data Availability

All datasets generated and analysed for this work are available in the main text and supplementary material. The code for data analysis is available at:https://github.com/CEMA-DataScience/Cross_border_risk.git

## Acknowledgements

This study was funded by the Gates Foundation (INV-044079) and Wellcome Trust (3088 12/Z/23/Z). We thank the Institut National de Santé Publique (INSP) and the Institut National de Recherche Biomédicale (INRB) of the Democratic Republic of the Congo for the outbreak situation reports, Flowminder for the mobility estimates, and the International Organization for Migration (IOM) and the Economic Community of Central African States (ECCAS) for cross-border mobility data.

## Notes

### Competing Interest Statement

The authors have declared no competing interest.

### Author Declarations

No ethical approval was required for this study

